# The use of antifilarial antibodies to guide lymphatic filariasis post-validation surveillance in the Dominican Republic

**DOI:** 10.64898/2026.12.21.26371104

**Authors:** Beatris Mario Martin, Karen E. S. Hamre, Helen J. Mayfield, Luccene Desir, Gregory S. Noland, Ronald Skewes-Ramm, Benn Sartorius, Eric Nilles, Colleen L Lau

## Abstract

**Introduction:** In December 2026, the Dominican Republic (DR) submitted its dossier to the World Health Organization (WHO) for validation of elimination of lymphatic filariasis (LF) as a public health problem. Compared to current antigen (Ag)-based diagnostic methods, antifilarial antibodies (Abs) may have higher sensitivity to detect potential signals of ongoing transmission. This study aimed to evaluate the utility of antifilarial Abs for identifying potential geographic locations and populations to prioritise during post-validation surveillance (PVS).

**Methods:** We tested serum samples from a 2021 nationwide community survey of individuals ≥5 years for antifilarial Abs (*Bm14* and *Wb123)* using multiplex bead assays. Seroprevalence was adjusted for study design, post-stratified by age and gender, and calculated for age groups and provinces. Differences in seroprevalence across demographic groups were investigated using Pearson’s chi-square test or Fisher exact test. Risk factors associated with Abs seropositivity were investigated using multivariable mixed-effects logistic regression.

**Results:** Among 6,660 participants, 510 (6.6%;95%CI 5.3-8.0%) and 269 (4.3%;3.2-5.4%) were seropositive for Bm14 and Wb123, respectively. Bm14 seroprevalence was higher in older age groups, peaking at 65 years and above (9.4%;4.1-18.0%), and Wb123 *seroprevalence* at 15-64 years (5.5%;3.0-9.0%). At the province level, there was no significant correlation between the two Abs. However, the highest seroprevalence for Bm14 (12.7%; 95%CI 5.8-23.1%) and for Wb123 (8.0*%; 95%CI 0.0-97.9)* were observed outside historical LF-endemic areas. Antifilarial Abs seropositivity were significantly associated with older age groups for *Bm14 (OR1.7; 95%CI 1.3-2.2)*, and with indigenous ethnicity for *Wb123 (OR 1.5; 95%CI 1.1-2.2)*.

**Conclusions:** Our findings support the use of antifilarial Abs to inform the development of targeted PVS strategies in the Dominican context.

**Author summary:** As more countries achieve WHO targets for elimination of lymphatic filariasis (LF) as a public health problem, an important challenge is determining how best to monitor for persistent or re-emerging transmission. Antibodies against the parasites that cause LF may help identify populations and geographical areas where transmission could still be occurring. However, their usefulness for surveillance remains largely unexplored in Latin America and the Caribbean. We tested blood samples from 6,660 participants in a nationwide survey conducted in the Dominican Republic in 2021 for two antifilarial antibodies, Bm14 and Wb123. We found that the two antibodies showed different patterns across age groups and geographical areas. Interestingly, the highest prevalence of both antibodies was observed outside areas historically recognised as endemic for LF. Although the presence of antibodies alone cannot confirm ongoing transmission, these findings highlight the importance of considering areas beyond historical transmission foci when planning post-validation surveillance. Our study illustrates both the potential and the challenges of using antifilarial antibodies to guide surveillance and emphasises the importance of interpreting antibody findings within the local epidemiological context. These findings could inform surveillance strategies in the Dominican Republic and other countries approaching or having achieved LF elimination as a public health problem.

## 1. Introduction

Lymphatic filariasis (LF) is a neglected tropical disease (NTD) caused by the filarial nematodes *Wuchereria bancrofti, Brugia malayi, and B. timori,* and transmitted by mosquitoes (1). In the DR, LF is caused by *W. bancrofti* and transmission is primarily mediated by *Culex quinquefasciatus*, a predominantly night-biting mosquito (2). In humans, the parasite causes progressive damage to the lymphatic vessels, which may lead to chronic morbidities such as lymphoedema and hydrocoele (3). In 2000, the World Health Organization (WHO) launched the Global Programme to Eliminate LF (GPELF) (4). The goal of this program was to eliminate the disease as a public health problem through programmatic steps inclusive of mapping to identify endemic areas, implementing annual rounds of mass drug administration (MDA) to reduce infection below transmission thresholds, conducting post-treatment surveillance, and alleviating suffering of those living with chronic LF comorbidities through morbidity management and disability prevention (MMDP). To assess whether transmission was successfully interrupted, transmission assessment surveys (TAS) among school-age children were recommended. By 2025, WHO validated 23 countries as having achieved elimination of LF as a public health problem (5). These countries are now facing another challenge – the need to develop efficient strategies for conducting post-validation surveillance (PVS) so that any resurgence is detected in a timely manner (6).

Among the countries that achieved validation of elimination of LF as a public health problem, resurgence and signals of ongoing transmission have been reported five to seven years after validation (7, 8). In response, WHO included a chapter dedicated to PVS strategies in the 2025 edition of its monitoring and evaluation manual (9). This document provides a starting point for national programs to adapt PVS activities to their context, recommending the use of at least two of the following four platforms: health facility screening, standardised surveys, molecular xenomonitoring (MX), and targeted surveys. However, designing a reliable and cost-effective framework for PVS using available diagnostics remains a challenge, particularly where healthcare resources are limited (10). The WHO Neglected Tropical Diseases Road Map for 2021-2030 encouraged national programmes to integrate surveillance across diseases (11). Because multiplex bead assays (MBAs) can measure antibody response to multiple pathogens (12) using a small sample volume and share the costs of sample collection and testing across multiple diseases, they gained momentum as an alternative survey strategy, particularly for diseases such as LF approaching elimination.

Previous studies have shown that as LF prevalence declines, the remaining infections become more clustered (13). As a result, residual pockets of ongoing transmission might be limited to small geographic areas, which are likely to be missed by conventional population-based antigen (Ag) surveys. This creates a need for surveillance strategies that improve the likelihood of identifying these foci of ongoing transmission. The development of new LF diagnostic tests is a growing research area, although an ideal candidate has not been identified (14). Antifilarial antibodies (Abs), such as Bm14 and Wb123, have been shown to have potentially higher sensitivity to detect signals of ongoing transmission in low seroprevalence contexts (15, 16), while simultaneously being easily incorporated into other existing surveillance activities (9). Antifilarial Abs seropositivity can precede detectable antigenemia, as Ab response may develop following infection with earlier developmental stages of the parasite, while circulating filarial Ag primarily reflects the presence of adult worms (17–19). Initial tests suggested that Bm14 was highly sensitive for identifying both *Wuchereria bancrofti* and *Brugia* infections, yet cross-reactivity with other filarial (e.g., *Loa loa*, *Onchocerca volvulus, Mansonella sp.*) and potentially with non-filarial infections (e.g., *Strongyloides*) may represent limitations in areas where LF co-exists with other endemic parasites (20, 21). Tests to detect Wb123 were later developed to specifically target the identification of *W. bancrofti* infection (*22*).

Three countries in the Americas remain endemic for LF: Guyana, Haiti, and the Dominican Republic (DR) (6). In the DR, baseline mapping conducted from 1999–2003 and finished in 2007 identified three endemic foci, the Southwest focus, La Ciénaga focus, and the East (23) (**Figure 1**). The national LF elimination program sequentially implemented MDA with albendazole and diethylcarbamazine in each focus beginning in the Southwest, which had the highest levels of baseline infection (23). The Southwest focus started MDA in 2002 and provided annual rounds in all endemic municipalities until 2006. In 2007, a final round of MDA was implemented in *bateyes* (settlement villages adjacent to agricultural plantations that historically house seasonal and long-term migrant workers), after which time post-treatment surveillance (PTS) began. La Ciénaga started MDA in 2004 and, after three rounds, had enough evidence from sentinel sites that Ag prevalence had been successfully reduced to 0% (23). The East focus started MDA in 2014. Based on sentinel-site results showing low baseline Ag prevalence and the success observed previously in La Ciénaga, MDA was halted in the East focus after three annual rounds. Based on results of PTS surveys conducted in each focus (*unpublished data*) and a nationwide survey conducted between 2022 and 2024 confirming low or absent Ag prevalence (24), the DR submitted its dossier to submit to WHO in December 2026 to validate LF elimination as a public health problem. Once validated, this significant milestone will advance the DR’s LF elimination program into the next phase: PVS.

**Figure 1.**
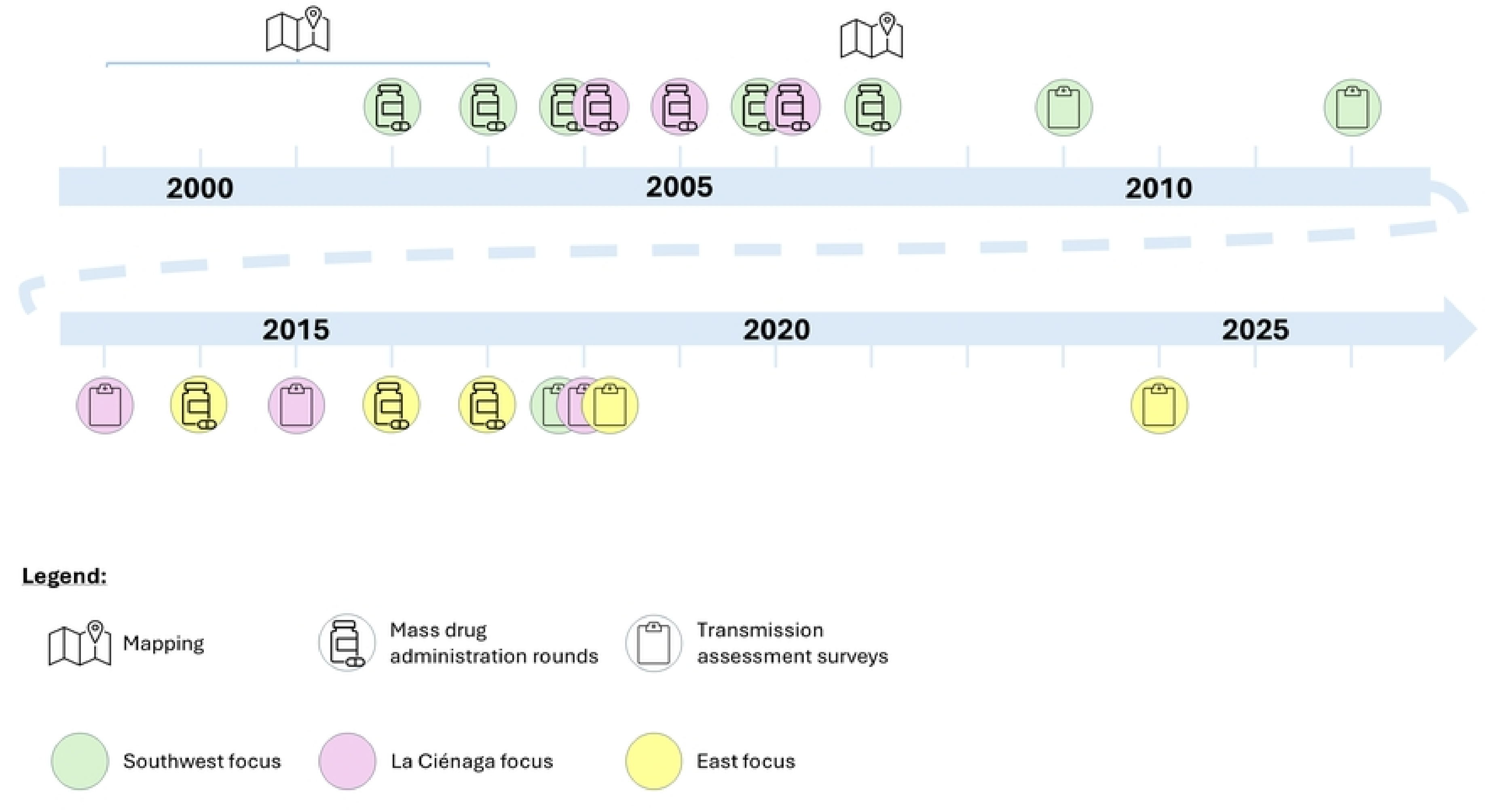
Timeline of the lymphatic filariasis elimination programmatic activities in each focus in the Dominican Republic, 1999-2025.

While interest in Ab-based surveillance for LF is gaining momentum globally (14), evidence supporting its use for PVS is limited, particularly in the Americas region. This study aims to evaluate the utility of antifilarial Abs (Bm14 and Wb123) for identifying geographic areas and demographic groups that may warrant prioritisation during LF PVS in the DR. To address this aim, this study had two objectives: i) to estimate the national and subnational adjusted seroprevalence of Bm14 and Wb123 antibodies; and ii) to identify demographic and geographic factors associated with higher antifilarial Ab seroprevalence.

## 2. Methods

### 2.1 Study location and population

The DR is located on the island of Hispaniola, which it shares with Haiti. It is the second most populous country in the Caribbean region with an estimated population of 10.5 million people in 2020. The country is divided into 31 provinces plus the National District, which are subdivided into 155 municipalities, 386 district municipalities, 1,565 sections and 12,565 communities. While only 20% of total communities (barrios or parajes) are classified as urban settings, 83% of the population lives in urban and semi-urban settings (25).

### 2.2 Data source

Between 30 June and 12 October 2021, a three-stage national, population-representative, cross-sectional serosurvey was conducted across 134 communities. This survey aimed to investigate seroprevalence of several acute febrile illnesses in the DR. The full description of the sampling design has been previously described (26). In summary, community selection was stratified to ensure (i) geographic coverage across the country, (ii) representation of urban and rural settings, (iii) adequate representation of Santo Domingo and Santiago, where a large proportion of the population resides, without allowing them to dominate the sample, (iv) sufficient sampling in municipalities involved in a longitudinal acute febrile illnesses surveillance study (San Pedro de Macorís in the San Pedro de Macorís province, and Moca in Espaillat province), and (v) inclusion of communities within formerly LF-endemic foci. Among the 134 surveyed communities, six were purposively selected because they were in LF-endemic foci. Municipalities included in the survey are presented in **Figure 2**. Selected households were approached, and all household members aged ≥5 years present at the time of the survey were invited to participate. Participation in the survey included an interview conducted in the participant’s preferred language (Spanish or Haitian Creole) to collect individual-level data (demographics, occupation, education), household-level data, and a venous blood sample.

**Figure 2.**
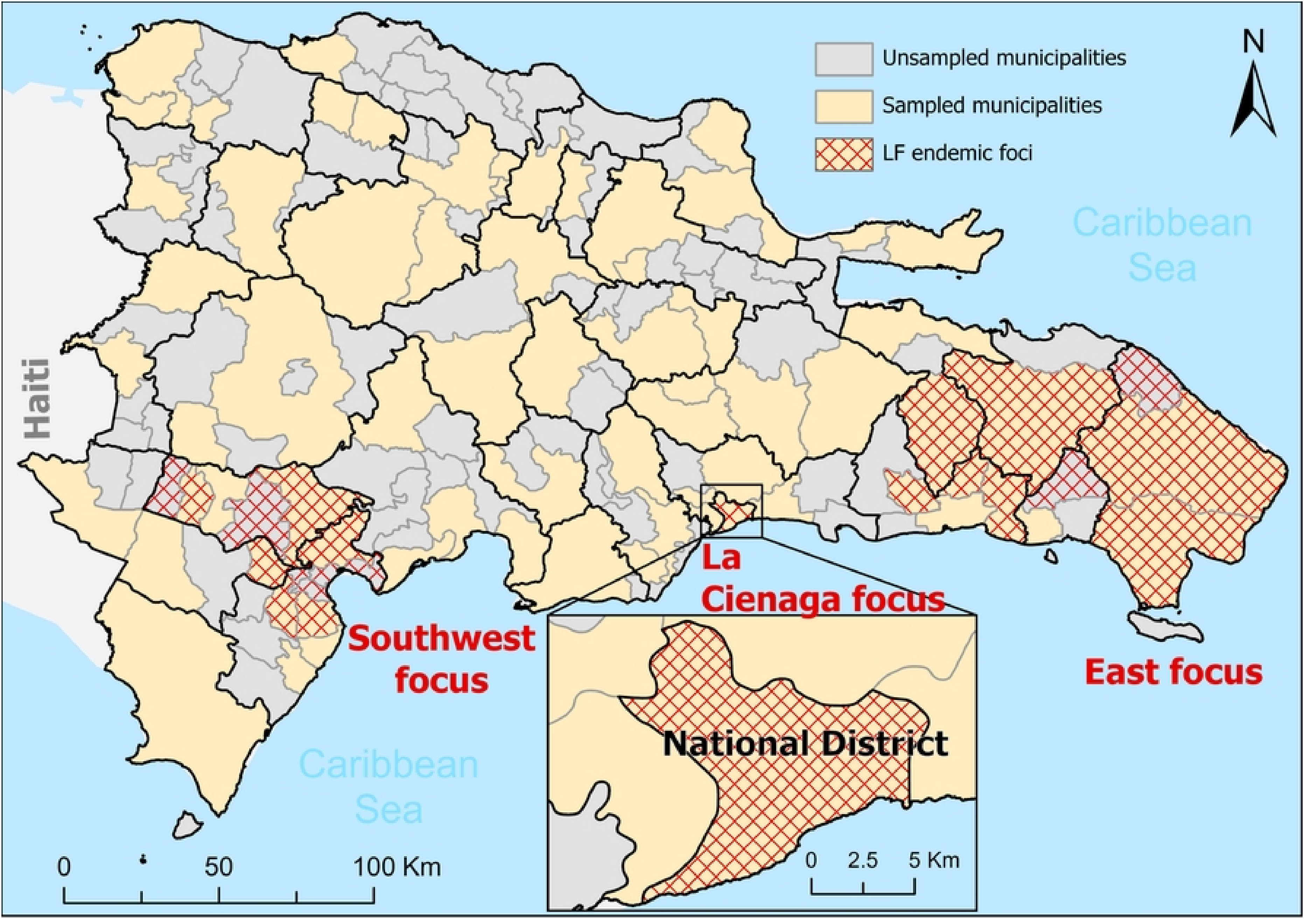
Geographic overview map of the Dominican Republic showing the municipality- (grey) and province-level (black) boundaries. Municipalities previously known to be endemic for lymphatic filariasis are highlighted with red crosshatching, and the three endemic foci are labelled in red. A map showing the names of each province is available in the **Supplementary material (S** Figure 1). Base layer from: https://data.humdata.org/dataset/cod-ab-dom. License information from: https://data.humdata.org/faqs/licenses

### 2.3 Laboratory analysis

Venous blood was collected from all participants, processed as sera and stored at −80°C. Samples were shipped to the U.S. Centers for Disease Control and Prevention’s (CDC) Zoonoses and Select Agent Laboratory, Bacterial Special Pathogens Branch (Atlanta, USA) for processing and analysis. All samples were tested for antifilarial Abs Bm14 and Wb123 using multiplex bead assays (MBA).

Sample plates were read on a Luminex MagPix® System. For internal quality control purposes, four controls were used for the MBA analyses: a buffer blank containing the assay buffer only (in order to subtract any background [bg] noise), two pools of reference sera from known Bm14 or Wb123 Ab-positives, respectively, and finally a negative control serum with known negative LF status. The Ab levels were reported as median fluorescence intensity (MFI), with bg fluorescence subtracted (MFI-bg). We applied finite mixture statistical models (FMMs) to explore seropositivity thresholds for natural logarithm function transformed MFI-bg to be used as cut-offs. A sensitivity analysis was conducted to compare four potential cut-offs for each Ab. The four potential cut-offs were defined based on the FMM: the mean of presumed seronegative class plus two, three, and four standard deviations (SD); and three SD greater than the mean response of a panel of 80 sera from U.S. non-travellers (i.e., as reported by the laboratory). The MFI-bg values and the results from this comparison are presented in the **Supplementary Material (FMM Sup. Material)**.

### 2.5 Statistical analyses

#### 2.5.1 Seroprevalence

Estimated seroprevalence was adjusted for demographic groups, accounting for study design and selection probability and post-stratified based on age and gender distribution. In summary, sampling weights were calculated as the inverse probability of selection at both cluster and household levels. Cluster-level probabilities were based on the number of clusters selected within each stratified region-urban/rural sampling frame, while household-level probabilities were based on the number of households sampled within each cluster. Final weights were obtained by multiplying cluster and household weights. A finite population correction was incorporated into the survey design specification. Seroprevalence estimates and 95% confidence intervals (CIs) were calculated using the ‘*survey’* package in R (27). CIs were obtained using the Korn-Graubard method (28), which uses the beta distribution with an effective sample size derived from the survey design-based variance of the estimated proportion. National and province-level seroprevalence estimates incorporated sampling weights and post-stratification by age and gender. If all participants sampled in one province came from a single community, generalisability of the seroprevalence estimates to the province as a whole was considered limited and 95%CIs were not reported. In addition, 95%CIs were not reported for some provinces with very low seroprevalence or sparse and unevenly distributed seropositive observations across age and gender groups. As the sampling design was not intended to provide representative estimates for individual municipalities, municipality-level results are presented as unweighted seroprevalence, calculated as the number of seropositive participants divided by the number tested. Participants with incomplete questionnaire data (missing individual-level demographic or exposure data) or missing laboratory results were excluded from the analysis. Where relevant, crude seroprevalence was compared between categorical groups using Pearson’s chi-square test or Fisher’s exact test, as appropriate. Pairwise comparisons used Rao-Scott-adjusted tests with Holm correction.

#### 2.5.2 Quartile classification

To explore the geographic distribution of concordant and discordant province-level Ab seroprevalence patterns, first adjusted seroprevalence estimates for Bm14 and Wb123 were independently classified into quartiles using the 25th, 50th, and 75th percentiles of their respective distributions. Quartile 1 (Q1) and Q4 represented provinces with the lowest and highest seroprevalence, respectively, for each Ab. Second, the two classifications were then combined to generate 16 possible bivariate categories (Q1– Q1, Q1–Q2, …, Q4–Q4), with Bm14 represented by the first quartile and Wb123 by the second. Finally, a province-level map was created, reflecting the combined classification of each province. When the results were discordant, Wb123 seroprevalence was prioritised, given its greater specificity for *W. bancrofti*.

#### 2.5.3 Risk factors

The covariates considered for the analyses included gender, age, ethnicity, country of birth, work environment, socioeconomic score, occupation, educational level, number of household members, community setting, and community LF-endemic foci status. The socioeconomic score was calculated based on the household access to (i) city water, (ii) home toilet, (iii) insect screens, (iv) air conditioning, and (v) vehicle ownership. Participants scored one point for any positive response, and zero in the absence of a positive response. Categories for all variables are summarised in **Table 2**.

**Table 2.**
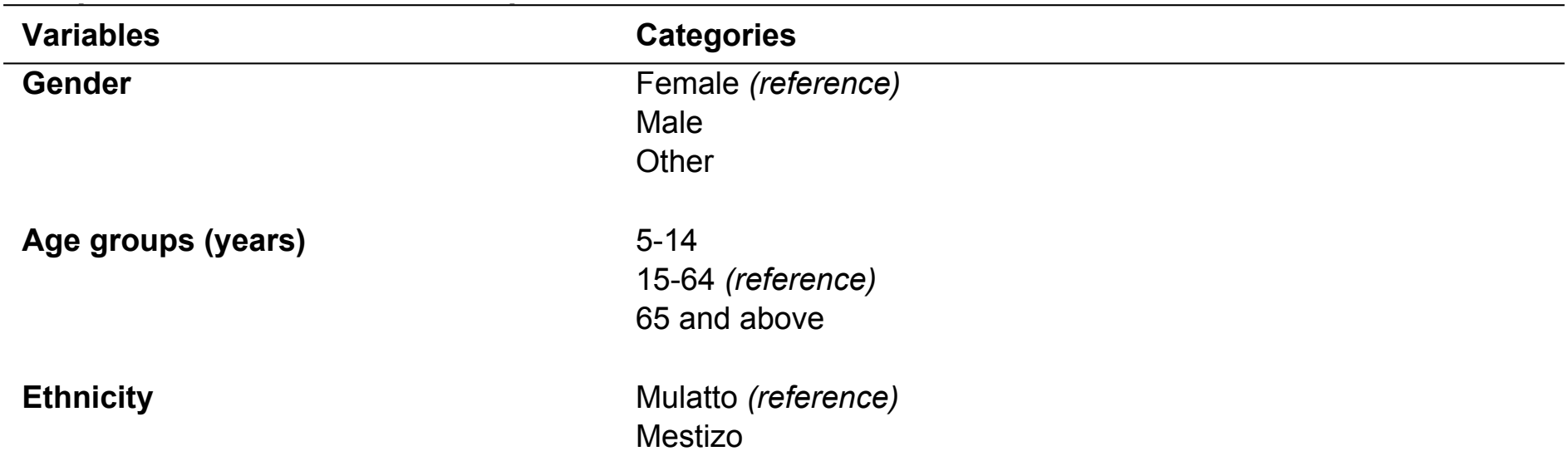
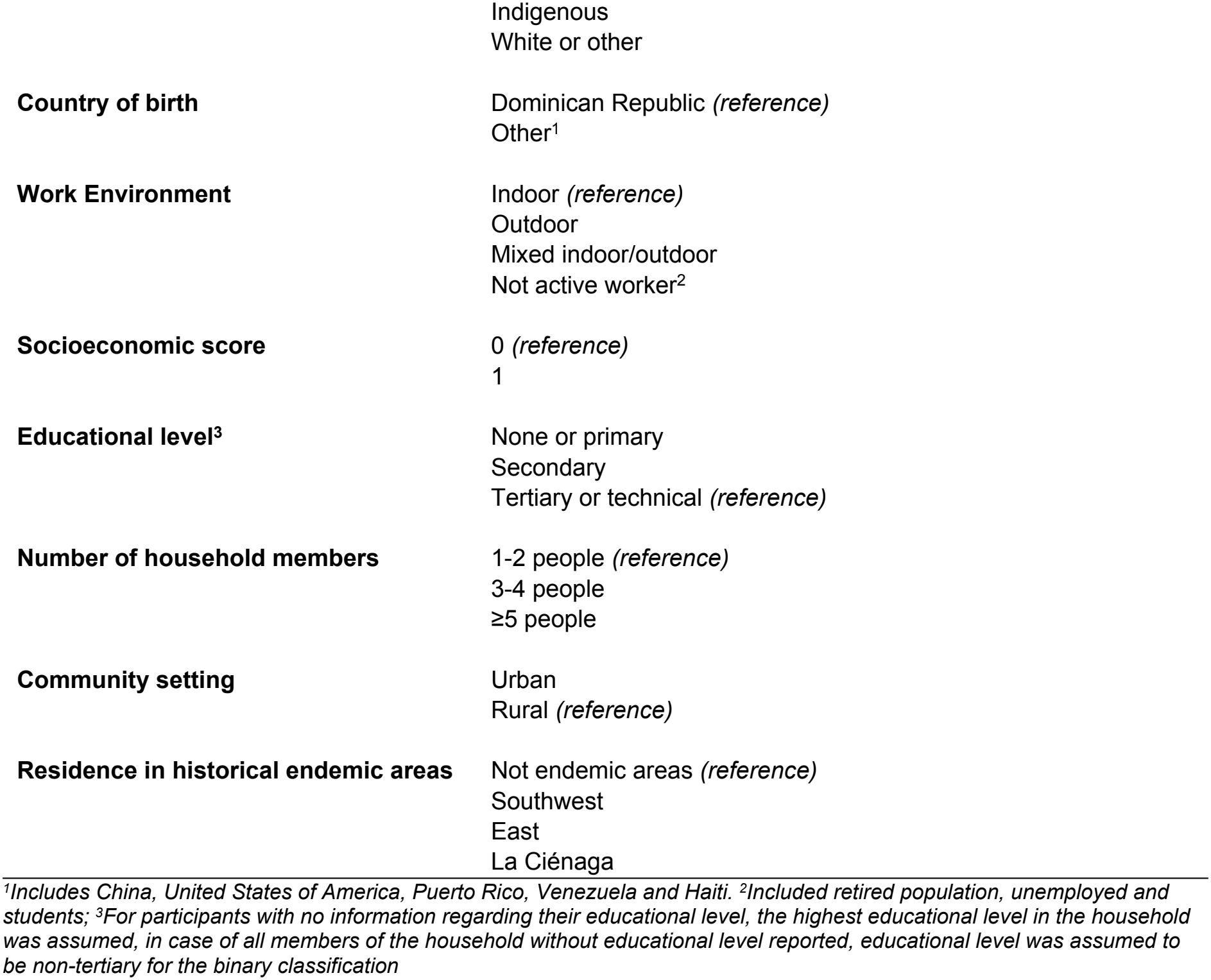
Variable categories used to characterise groups with high antifilarial antibodies seroprevalence, Dominican Republic, June-October 2021.

| **Variables** | **Categories** |
|---|---|
| **Gender** | Female *(reference)* |
|  | Male |
|  | Other |
| **Age groups (years)** | 5-14 |
|  | 15-64 *(reference)* |
|  | 65 and above |
| **Ethnicity** | Mulatto *(reference)* |
|  | Mestizo |
|  | Indigenous |
|  | White or other |
| **Country of birth** | Dominican Republic *(reference)* |
|  | Other<sup>1</sup> |
| **Work Environment** | Indoor *(reference)* |
|  | Outdoor |
|  | Mixed indoor/outdoor |
|  | Not active worker<sup>2</sup> |
| **Socioeconomic score** | 0 *(reference)* |
|  | 1 |
| **Educational level<sup>3</sup>** | None or primary |
|  | Secondary |
|  | Tertiary or technical *(reference)* |
| **Number of household members** | 1-2 people *(reference)* |
|  | 3-4 people |
|  | ≥5 people |
| **Community setting** | Urban |
|  | Rural *(reference)* |
| **Residence in historical endemic areas** | Not endemic areas *(reference)* |
|  | Southwest |
|  | East |
|  | La Ciénaga |

*<sup>1</sup>Includes China, United States of America, Puerto Rico, Venezuela and Haiti. <sup>2</sup>Included retired population, unemployed and students; <sup>3</sup>For participants with no information regarding their educational level, the highest educational level in the household was assumed, in case of all members of the household without educational level reported, educational level was assumed to be non-tertiary for the binary classification*

To select the final risk factors for the model, the association between variables and the antifilarial Ab seropositivity was first assessed by a univariable mixed-effects logistic regression, which incorporated household level as a random effect. Models were fitted by maximum likelihood using adaptive Gauss-Hemite quadrature with 10 quadrature points, implemented in the *glmer()* function of the R package *lme4*. Variables with a *P-value* of ≥0.25 were excluded. Collinearity between the remaining variables was assessed using the Variance Inflation Factor (VIF). A VIF exceeding 10 was considered indicative of high collinearity, and variables above this threshold were excluded using a stepwise approach, until VIF of all remaining variables were below 10. In the multivariable mixed-effects model, the household level was again included as a random effect. Associations between outcomes and variables were considered statistically significant if the 95% confidence interval (95%CI) of the estimated odds ratio (OR) excluded one. Associations between antifilarial Ab seropositivity and variables were explored at the national level and for each LF-endemic foci.

At the endemic foci level, analyses were conducted by combining data from the Southwest and La Ciénaga foci, as these two foci shared similar timing of implementation of LF elimination programmatic activities and sample sizes in each focus were small (371 and 346 participants, respectively). The East focus (629 participants) was analysed separately.

### 2.6 Ethical approval

Ethical approval was obtained from the National Council of Bioethics in Health (CONABIOS), Santo Domingo, DR (013-2019), the Institutional Review Board of Pedro Henríquez Ureña National University, Santo Domingo, DR; the Mass General Brigham Human Research Committee, Boston, USA (2019P000094); and the Human Research Ethics Committee of The University of Queensland, Brisbane, Australia (2022/HE001475).

All participants aged ≥18 years provided written consent. For participants <18 years, except emancipated minors, consent was obtained from the parent or legal guardian. Participants between 14–17 years provided written assent, and between 7–13 years provided verbal assent. Study procedures and reporting adhered to STROBE guidelines (29).

## 3. Results

### 3.1 Study population demographics

Among the 6,660 participants with valid antifilarial Ab results, the mean age was 41 years (range: 6– 97, IQR: 23–58) and 62% were female. Among the 134 communities included in this study, 25 (18.7%) were located in LF-endemic foci (six targeted and 19 randomly selected). These communities accounted for 1,346 participants (20.2% of the study population). The total number of households included in this analysis was 3,826, of which 2,063 (53.9%) had only one participant included. Seven provinces had only one sampled community (**Supplementary Table 4**).

### 3.2 Seroprevalence of antifilarial antibodies by demographic groups

Bm14 seropositivity was identified in 510 participants (6.6%; 95% CI 5.2–8.4%) and Wb123 seropositivity in 269 (4.3%; 3.2–5.7%). Dual antifilarial Ab positivity was observed in 28 participants (0.43%; 0.18–0.87%).

Bm14 seroprevalence was higher in the eldest age group (≥65 years) (9.4%; 4.1–18.0%) and Wb123 seroprevalence among adults aged 15–64 years (5.5%; 3.0–9.0%) (**Figure 3)**.

**Figure 3.**
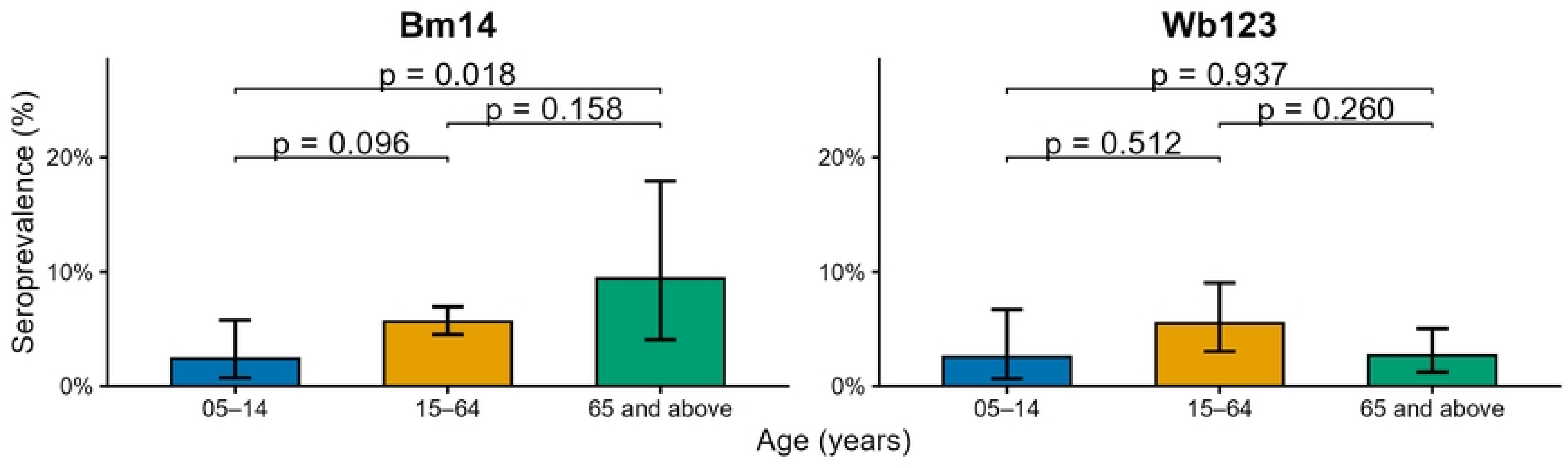
Adjusted seroprevalence of antifilarial antibodies and 95% confidence interval by age group, Dominican Republic, 2021. Pairwise comparisons used Rao-Scott-adjusted tests with Hom correction.

Bm14 seroprevalence was 5.5% (3.8–7.6%) in females and 4.7% (2.9–7.2%) in males. Wb123 seroprevalence was 4.1% (3.0–5.5%) in females and 5.1% (2.6–8.8%) in males. Differences in seroprevalence across males and females were not statistically significant for either of the antifilarial antibodies. Bm14 and Wb123 seroprevalence varied between non-endemic and endemic areas, and within the endemic foci; however, the differences were not statistically significant (**Table 3**). The East focus presented the highest adjusted Bm14 seroprevalence (7.1%; 4.4–10.7%), whereas the Southwest focus presented the highest Wb123 seroprevalence (6.2%; 3.9–9.2%). Additional analyses exploring antifilarial antibody seroprevalence distribution by age groups, gender, and community setting are presented in **Supplementary Figures 4–5**.

**Table 3.**
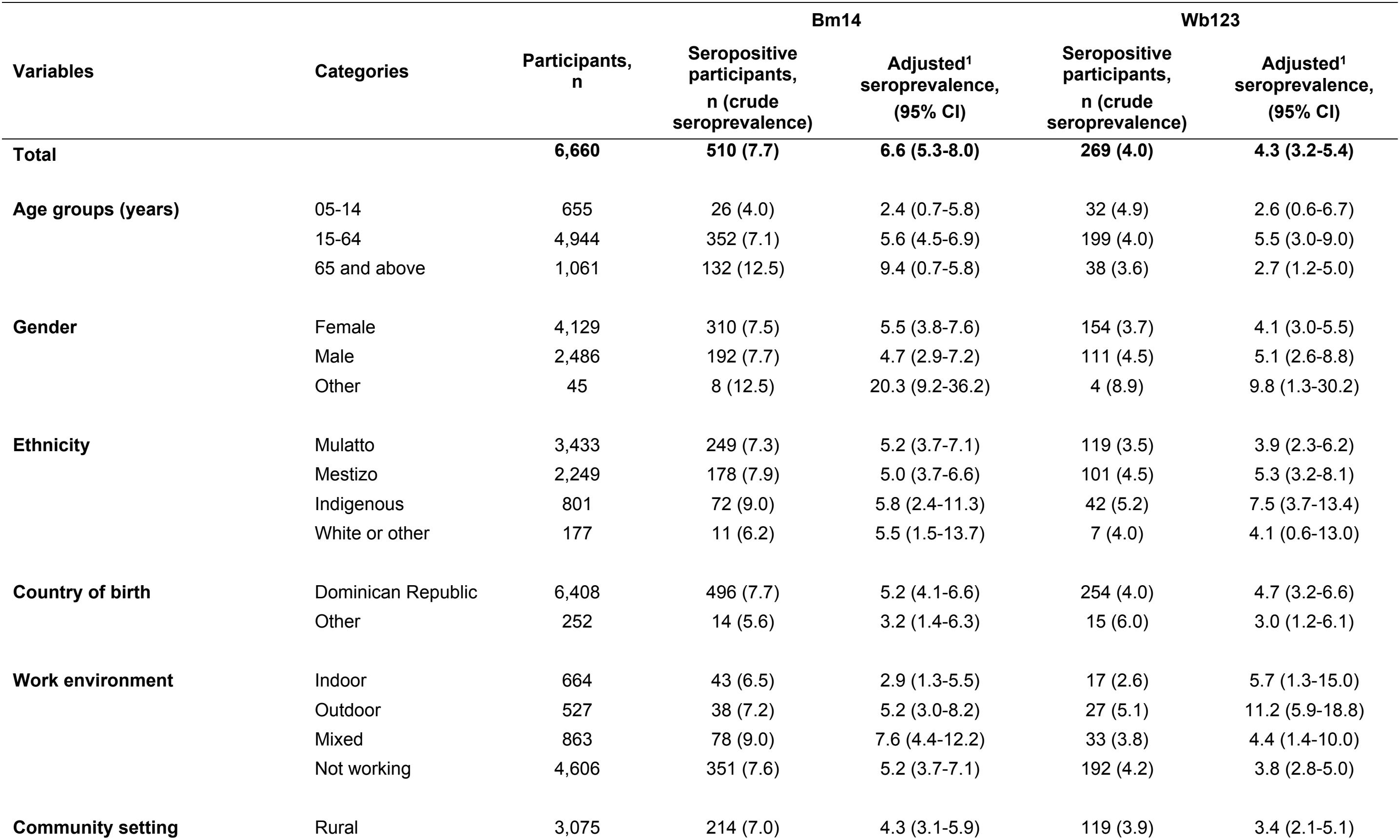
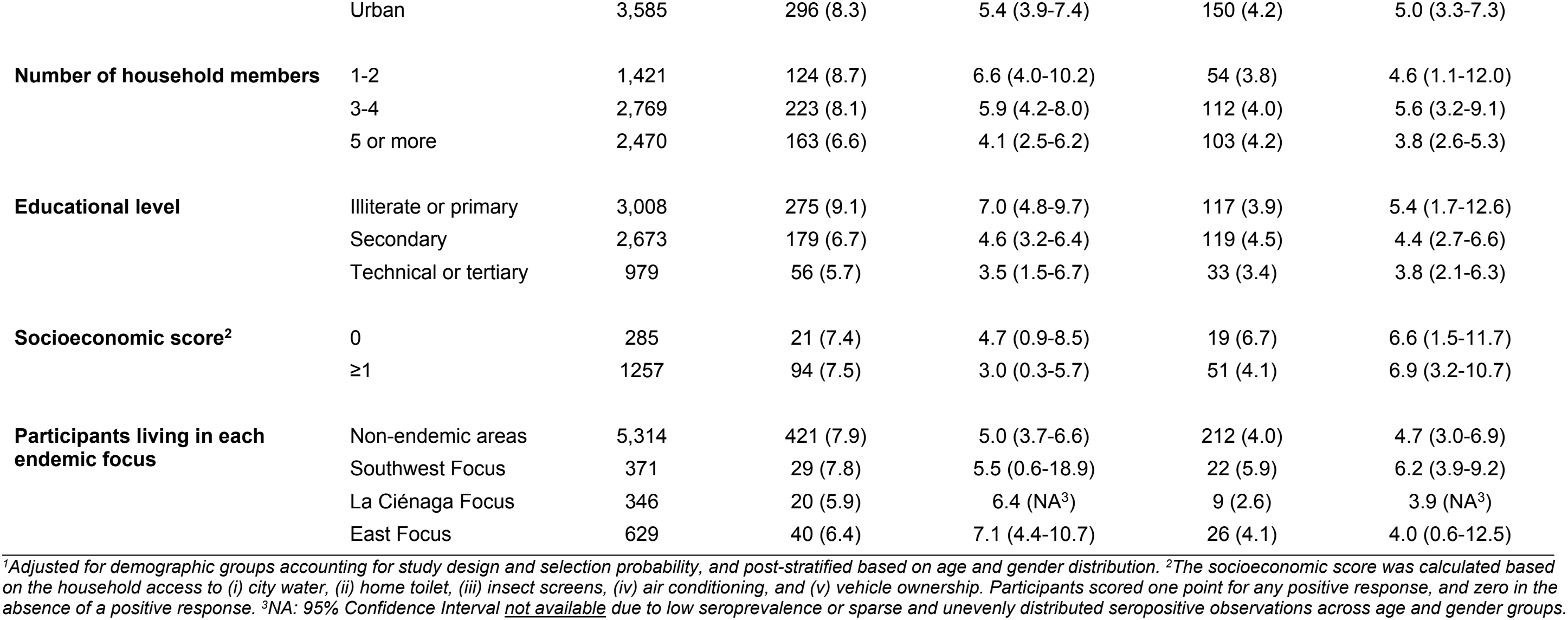
Seroprevalence of antifilarial antibodies (Bm14 and Wb123), by demographics and residence in historical lymphatic filariasis endemic foci, Dominican Republic, June-October 2021.

| **Variables** | **Categories** | **Participants, n** | **Bm14** |  | **Wb123** |  |
|  |  |  | **Seropositive participants,<br>n (crude seroprevalence)** | **Adjusted<sup>1</sup> seroprevalence,<br>(95% CI)** | **Seropositive participants,<br>n (crude seroprevalence)** | **Adjusted<sup>1</sup> seroprevalence,<br>(95% CI)** |
|---|---|---|---|---|---|---|
| **Total** |  | **6,660** | **510 (7.7)** | **6.6 (5.3-8.0)** | **269 (4.0)** | **4.3 (3.2-5.4)** |
| **Age groups (years)** | 05-14 | 655 | 26 (4.0) | 2.4 (0.7-5.8) | 32 (4.9) | 2.6 (0.6-6.7) |
|  | 15-64 | 4,944 | 352 (7.1) | 5.6 (4.5-6.9) | 199 (4.0) | 5.5 (3.0-9.0) |
|  | 65 and above | 1,061 | 132 (12.5) | 9.4 (0.7-5.8) | 38 (3.6) | 2.7 (1.2-5.0) |
| **Gender** | Female | 4,129 | 310 (7.5) | 5.5 (3.8-7.6) | 154 (3.7) | 4.1 (3.0-5.5) |
|  | Male | 2,486 | 192 (7.7) | 4.7 (2.9-7.2) | 111 (4.5) | 5.1 (2.6-8.8) |
|  | Other | 45 | 8 (12.5) | 20.3 (9.2-36.2) | 4 (8.9) | 9.8 (1.3-30.2) |
| **Ethnicity** | Mulatto | 3,433 | 249 (7.3) | 5.2 (3.7-7.1) | 119 (3.5) | 3.9 (2.3-6.2) |
|  | Mestizo | 2,249 | 178 (7.9) | 5.0 (3.7-6.6) | 101 (4.5) | 5.3 (3.2-8.1) |
|  | Indigenous | 801 | 72 (9.0) | 5.8 (2.4-11.3) | 42 (5.2) | 7.5 (3.7-13.4) |
|  | White or other | 177 | 11 (6.2) | 5.5 (1.5-13.7) | 7 (4.0) | 4.1 (0.6-13.0) |
| **Country of birth** | Dominican Republic | 6,408 | 496 (7.7) | 5.2 (4.1-6.6) | 254 (4.0) | 4.7 (3.2-6.6) |
|  | Other | 252 | 14 (5.6) | 3.2 (1.4-6.3) | 15 (6.0) | 3.0 (1.2-6.1) |
| **Work environment** | Indoor | 664 | 43 (6.5) | 2.9 (1.3-5.5) | 17 (2.6) | 5.7 (1.3-15.0) |
|  | Outdoor | 527 | 38 (7.2) | 5.2 (3.0-8.2) | 27 (5.1) | 11.2 (5.9-18.8) |
|  | Mixed | 863 | 78 (9.0) | 7.6 (4.4-12.2) | 33 (3.8) | 4.4 (1.4-10.0) |
|  | Not working | 4,606 | 351 (7.6) | 5.2 (3.7-7.1) | 192 (4.2) | 3.8 (2.8-5.0) |
| **Community setting** | Rural | 3,075 | 214 (7.0) | 4.3 (3.1-5.9) | 119 (3.9) | 3.4 (2.1-5.1) |
|  | Urban | 3,585 | 296 (8.3) | 5.4 (3.9-7.4) | 150 (4.2) | 5.0 (3.3-7.3) |
| **Number of household members** | 1-2 | 1,421 | 124 (8.7) | 6.6 (4.0-10.2) | 54 (3.8) | 4.6 (1.1-12.0) |
|  | 3-4 | 2,769 | 223 (8.1) | 5.9 (4.2-8.0) | 112 (4.0) | 5.6 (3.2-9.1) |
|  | 5 or more | 2,470 | 163 (6.6) | 4.1 (2.5-6.2) | 103 (4.2) | 3.8 (2.6-5.3) |
| **Educational level** | Illiterate or primary | 3,008 | 275 (9.1) | 7.0 (4.8-9.7) | 117 (3.9) | 5.4 (1.7-12.6) |
|  | Secondary | 2,673 | 179 (6.7) | 4.6 (3.2-6.4) | 119 (4.5) | 4.4 (2.7-6.6) |
|  | Technical or tertiary | 979 | 56 (5.7) | 3.5 (1.5-6.7) | 33 (3.4) | 3.8 (2.1-6.3) |
| **Socioeconomic score<sup>2</sup>** | 0 | 285 | 21 (7.4) | 4.7 (0.9-8.5) | 19 (6.7) | 6.6 (1.5-11.7) |
|  | ≥1 | 1257 | 94 (7.5) | 3.0 (0.3-5.7) | 51 (4.1) | 6.9 (3.2-10.7) |
| **Participants living in each endemic focus** | Non-endemic areas | 5,314 | 421 (7.9) | 5.0 (3.7-6.6) | 212 (4.0) | 4.7 (3.0-6.9) |
|  | Southwest Focus | 371 | 29 (7.8) | 5.5 (0.6-18.9) | 22 (5.9) | 6.2 (3.9-9.2) |
|  | La Ciénaga Focus | 346 | 20 (5.9) | 6.4 (NA<sup>3</sup>) | 9 (2.6) | 3.9 (NA<sup>3</sup>) |
|  | East Focus | 629 | 40 (6.4) | 7.1 (4.4-10.7) | 26 (4.1) | 4.0 (0.6-12.5) |

*<sup>1</sup>Adjusted for demographic groups accounting for study design and selection probability, and post-stratified based on age and gender distribution. <sup>2</sup>The socioeconomic score was calculated based on the household access to (i) city water, (ii) home toilet, (iii) insect screens, (iv) air conditioning, and (v) vehicle ownership. Participants scored one point for any positive response, and zero in the absence of a positive response. <sup>3</sup>NA: 95% Confidence Interval not available due to low seroprevalence or sparse and unevenly distributed seropositive observations across age and gender groups.*

### 3.3 Seroprevalence of antifilarial antibodies by geographic areas and quartile classification

Among provinces, Monte Cristi had the highest adjusted Bm14 Ab seroprevalence, at 12.7% (5.8– 23.1%). Two other provinces showed similarly high seroprevalence: Santiago Rodríguez, 12.1% (95%CI not reported) and San José de Ocoa, 11.7% (95%CI not reported). These three high seroprevalence provinces are located outside historically known LF-endemic foci (**Supplementary Table 5**). When surveyed provinces were grouped into quartiles according to their adjusted seroprevalence, among the seven provinces in the highest quartile, none included historical LF-endemic areas (municipalities).

Sánchez Ramírez was the province with the highest adjusted Wb123 Ab seroprevalence, at 8.0% (0.0– 97.9%). Other provinces showed similar or even higher seroprevalence: Puerto Plata (11.9%; 95%CI not reported), Hato Mayor (8.1%; 95%CI not reported) and Santiago Rodríguez (7.0%; 95%CI not reported). Three of the eight provinces classified as the highest Wb123 Ab seroprevalence quartile included historical LF-endemic municipalities: Hato Mayor (8.1%), San Pedro de Macorís (6.0%; 95%CI 2.6–11.6%), and Independencia (5.2%; 95%CI 0.0–34.0%).

Santiago Rodríguez and Valverde provinces were included in the highest seroprevalence quartile for both Bm14 and Wb123 Abs. These provinces are located in the country’s northwest region, which was never considered endemic for LF. Although there was agreement between Bm14 and Wb123 Abs seroprevalence in these two provinces, a 95% CI was not reported. For these two provinces, limitations regarding the reporting of the 95%CI were due to limitations on the generalisability of the seroprevalence estimates to the province as a whole. For Santiago Ramírez, seroprevalence was estimated based on the results of 62 participants from two communities of San Ignacio de Sabaneta, one of the three municipalities that make up this province. For Valverde, 51 participants from two communities in two municipalities (Esperanza and Laguna Salada) of the three municipalities that make up this province were included to calculate seroprevalence estimates. Of the six provinces that share borders with Santiago Rodríguez and Valverde, two (Dajabón and Elías Piña) were included in the lowest seroprevalence quartile for both Bm14 and Wb123 Abs **(Figure 3**).

**Figure 3. Geographic distribution and concordance of Bm14 and Wb123 antibodies seroprevalence across provinces.** Province-level adjusted seroprevalence estimates were independently classified into quartiles for Bm14 and Wb123. The relationship between Bm14 and Wb123 seroprevalence and corresponding quartile classifications is shown in (bottom right), while the geographic distribution of the 16 bivariate quartile combinations is shown in (top right). Base layer from: https://data.humdata.org/dataset/cod-ab-dom. License information from: https://data.humdata.org/faqs/licenses

### 3.4 Seroprevalence of antifilarial antibodies by demographic groups at historical endemic foci

Among the 1,346 participants residing in historically LF-endemic areas, 371 were from the Southwest focus (27.6%), 346 from the La Ciénaga focus (25.7%), and 629 from the East focus (46.7%).

Adjusted seroprevalence was 5.5%, 6.4%, and 7.1% for Bm14 and 6.2%, 3.9%, and 4.0% for Wb123 in the Southwest, La Ciénaga, and East foci, respectively (**Table 3**). Adjusted seroprevalence across age groups varied between the three foci and the non-endemic areas (**Figure 4**). In the two endemic foci where the last round of MDA was distributed in 2006 and 2007 (i.e., La Ciénaga and Southwest, respectively), participants aged 5–14 years were born after MDA and would not have been offered antifilarial treatment. Crude Bm14 seroprevalence among participants aged 5–14 years was lower than among those aged 15 years and above, who could have been eligible for MDA (2.8% vs 7.3%). Using Fisher’s exact test to compare the crude seroprevalence of participants aged 15 years and above (n=47/645) with those aged 5–14 years (n=2/72), the OR was 2.75 (95% CI: 0.65–11.57; p-value 0.219) (**Supplementary Table 5**). For Wb123 Ab, the crude seroprevalence was similar between participants aged 5–14 and 15 years and above (5.6% vs. 4.2%). Using Fisher’s exact test to compare the crude seroprevalence of participants aged 15 years and above (n=27) with those aged 5–14 years (n=4), the OR was 0.74 (95% CI 0.25– 2.19, p-value: 0.759) (**Supplementary Table 6**).

**Figure 4:**
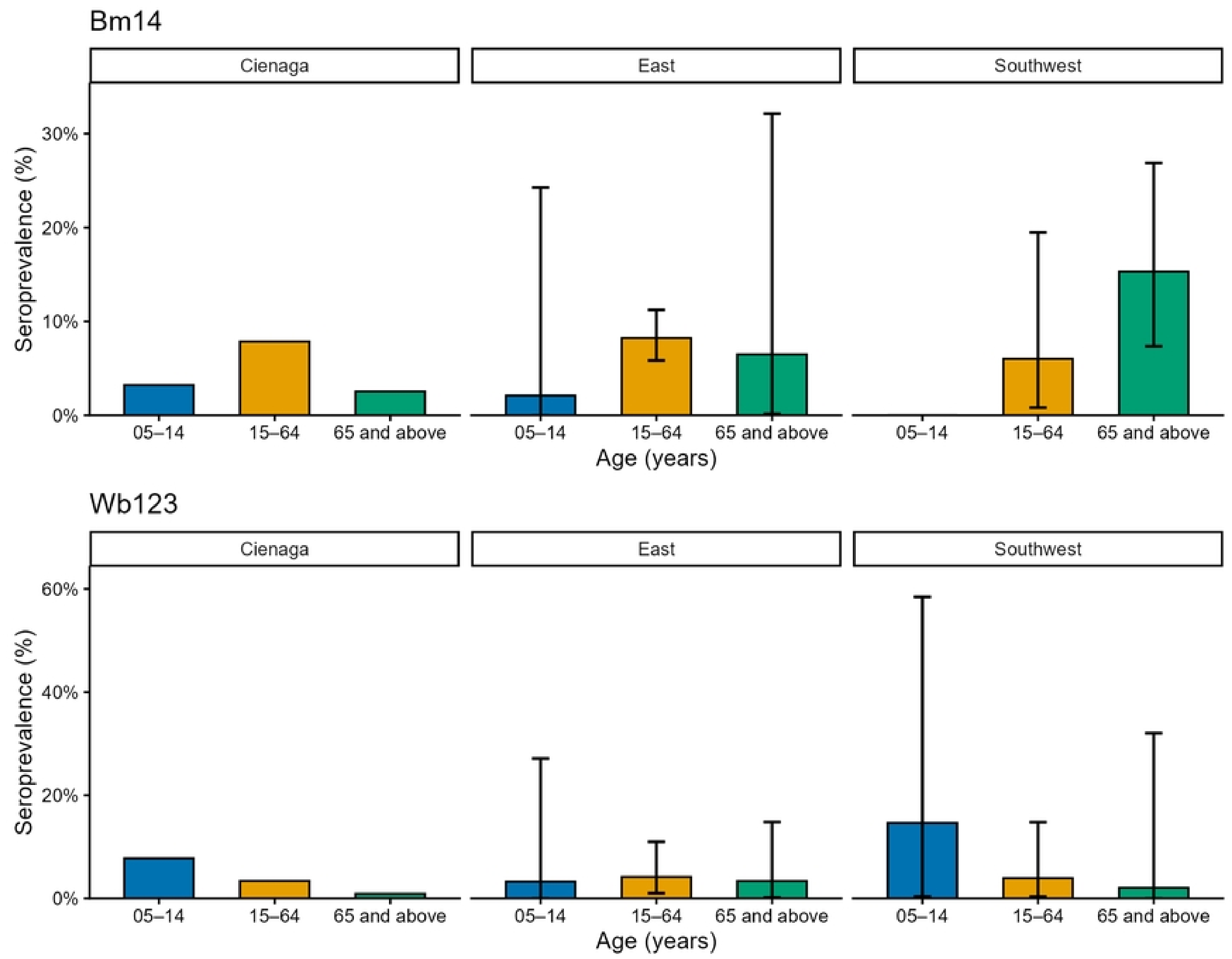
Adjusted seroprevalence of antifilarial antibodies Bm14 (panel A) and Wb123 (panel B) by age groups and historical lymphatic filariasis endemic areas, Dominican Republic, Jun-Oct 2021.

Adjusted seroprevalence of Bm14 and Wb123 Abs by demographic for each LF-endemic foci are summarised in **Supplementary Tables 7–8**. La Ciénaga is in the Santo Domingo metropolitan area; therefore, all communities from this focus were classified as urban settings. In the sampled communities in the East focus, crude Bm14 was significantly higher among participants living in urban settings than in rural settings (10.5% vs 4.7%; OR 2.38 (95%CI 1.2–4.6); Fisher’s exact *p=0.015*).

Similarly, crude Wb123 Ab was higher among participants living in urban vs. rural settings; however, this difference was not statistically significant (6.1% vs 3.3%; OR 1.87 (95%CI 0.8–4.2), Fisher’s exact *p=0.187*). The same pattern was observed in communities sampled in the Southwest focus, crude Bm14 Ab and Wb123 Ab seroprevalence were higher among participants living in urban than rural settings, with no statistically significant difference identified (Bm14 9.7% vs 4.8%, respectively; OR 2.1 (95%CI 0.9–5.5); Fisher’s exact *p= 0.123*; and Wb123 6.6% vs 4.6%, respectively; OR 1.4 (95%CI 0.6–3.8), Fisher’s exact *p= 0.630*). 3.4 Risk factors associated with antifilarial antibodies seropositivity

At the national level, no variables were excluded from the multivariable mixed-effects logistic regression model based on the collinearity assessment for either antibody (**Supplementary Table 9– 10**). The multivariable model identified that age groups, educational level and household setting were significantly associated with Bm14 seropositivity (**Table 4**). Age group 5–14 years showed an OR of 0.6 (95%CI 0.4–0.9), while 65 years and above showed an OR of 1.7 (95%CI 1.3–2.2). Suggesting that, compared to those aged 15–64 years, younger age groups (5–14 years) had a lower probability of Bm14 Ab seropositivity and older age groups (65 years and above) a higher probability. Compared to tertiary or technical educational level, lower educational levels were associated with a higher probability of Bm14 seropositivity, although only statistically significant for primary or no formal education (OR 1.4; 95%CI 1.0–2.0). Finally, Bm14 seropositivity was more likely in those households in urban settings compared to rural settings (OR1.3; 95%CI 1.1–1.6). For Wb123, the multivariable model indicated a significantly higher OR of seropositivity among the indigenous ethnicity (OR 1.5; 95%CI 1.1–2.2). Participants living in historical LF-endemic foci were not significantly more likely to be seropositive for Bm14 or Wb123 antibodies.

**Table 4.** Univariable and multivariable predictors for antifilarial antibodies Bm14 and Wb123 seropositivity, Dominican Republic, Jun-Oct 2021.

|  | **Bm14** |  |  |  | **Wb123** |  |  |  |
|  | **Univariable model** |  | **Multivariable model** |  | **Univariable model** |  | **Multivariable model** |  |
| **Covariate** | **Odds ratio (95% CI)** | **P-value<sup>1</sup>** | **Odds ratio (95% CI)** | **P-value<sup>2</sup>** | **Odds ratio (95% CI)** | **P-value<sup>1</sup>** | **Odds ratio (95% CI)** | **P-value<sup>2</sup>** |
|---|---|---|---|---|---|---|---|---|
| **Age groups (years)** |  |  |  |  |  |  |  |  |
| 05–14 | 0.5 (0.4–0.8) | **0.003** | 0.6 (0.4–0.9) | **0.007** | 1.2 (0.8-1.8) | 0.299 | NA |  |
| 15–64 | Ref |  |  |  |  |  |  |  |
| 65 and above | 1.9 (1.5–2.3) | **<0.001** | 1.7 (1.3–2.2) | **<0.001** | 0.9 (0.6–1.3) | 0.501 | NA |  |
| **Gender<sup>3</sup>** |  |  |  |  |  |  |  |  |
| Female | Ref |  |  |  |  |  |  |  |
| Male | 1.0 (0.9–1.2) | 0.748 | NA |  | 1.2 (0.9–1.6) | **0.140** | 1.2 (0.9–1.6) | 0.174 |
| **Ethnicity** |  |  |  |  |  |  |  |  |
| Mulatto | Ref |  |  |  |  |  |  |  |
| Mestizo | 1.1 (0.9–1.4) | 0.353 | 1.2 (0.9–1.5) | 0.138 | 1.3 (1.0–1.7) | **0.051** | 1.2 (0.9–1.6) | 0.182 |
| Indigenous | 1.3 (1.0–1.7) | *0.098* | 1.3 (0.9–1.7) | 0.108 | 1.5 (1.1–2.2) | **0.019** | 1.5 (1.1–2.2) | **0.023** |
| White or other | 0.8 (0.4–1.6) | 0.597 | 0.9 (0.5–1.7) | 0.707 | 1.1 (0.5–2.5) | 0.730 | 1.2 (0.5–2.5) | 0.730 |
| **Country of birth** |  |  |  |  |  |  |  |  |
| Dominican Republic | Ref |  |  |  |  |  |  |  |
| Other | 0.7 (0.4–1.2) | *0.201* | 0.6 (0.4–1.1) | 0.121 | 1.5 (0.9–2.6) | **0.118** | 1.4 (0.8–2.4) | 0.303 |
| **Work environment** |  |  |  |  |  |  |  |  |
| Indoor | Ref |  |  |  |  |  |  |  |
| Outdoor | 1.1 (0.7–1.8) | 0.605 | 1.0 (0.6–1.6) | 0.980 | 2.1 (1.1–3.8) | **0.022** | 1.8 (0.9–3.5) | 0.074 |
| Mixed | 1.5 (1.0–2.2) | *0.065* | 1.3 (0.9–2.0) | 0.143 | 1.5 (0.8–2.7) | **0.172** | 1.3 (0.7–2.4) | 0.391 |
| Not working | 1.2 (0.9–1.7) | 0.290 | 1.1 (0.8–1.6) | 0.502 | 1.7 (1.0–2.7) | **0.049** | 1.6 (1.0–2.6) | 0.077 |
| **Community setting** |  |  |  |  |  |  |  |  |
| Rural | Ref |  |  |  |  |  |  |  |
| Urban | 1.2 (1–1.5) | *0.051* | 1.3 (1.1–1.6) | **0.011** | 1.1 (0.8–1.4) | 0.516 | NA |  |
| **Number of household members (people/household)** |  |  |  |  |  |  |  |  |
| 1–2 | Ref |  |  |  |  |  |  |  |
| 3–4 | 0.9 (0.7–1.2) | 0.471 | 1.1 (0.8–1.4) | 0.592 | 1.1 (0.8–1.5) | 0.701 | NA |  |
| 5 or more | 0.7 (0.6–0.9) | **0.017** | 0.9 (0.7–1.2) | 0.422 | 1.1 (0.8–1.5) | 0.572 |  |  |
| **Household educational level** |  |  |  |  |  |  |  |  |
| Illiteracy or primary | 1.7 (1.2–2.3) | **0.001** | 1.4 (1.0–2.0) | **0.024** | 1.2 (0.8–1.7) | 0.459 | 1.0 (0.6–1.4) | 0.811 |
| Secondary | 1.2 (0.9–1.6) | 0.270 | 1.2 (0.9–1.6) | 0.294 | 1.3 (0.9–2.0) | *0.149* | 1.2 (0.8–1.8) | 0.401 |
| Technical or tertiary | Ref |  |  |  |  |  |  |  |
| **Socioeconomic score** |  |  |  |  |  |  |  |  |
| 0 | Ref |  |  |  |  |  |  |  |
| ≥1 | 1.0 (0.6–1.6) | 0.926 | NA |  | 1.7 (1.1–2.9) | **0.023** | 1.5 (0.9–2.5) | 0.101 |
| **LF historical endemic foci** |  |  |  |  |  |  |  |  |
| Non–endemic areas | Ref |  |  |  |  |  |  |  |
| Southwest | 1.0 (0.7–1.5) | 0.956 | 1.0 (0.7–1.5) | 0.931 | 1.5 (1.0–2.4) | **0.071** | 1.5 (0.9–2.3) | 0.113 |
| La Ciénaga | 0.7 (0.4–1.1) | *0.150* | 0.6 (0.4–1.0) | 0.051 | 0.6 (0.3–1.3) | **0.200** | 0.7 (0.3–1.3) | 0.222 |
| East | 0.8 (0.6–1.1) | *0.164* | 0.8 (0.6–1.1) | 0.205 | 1.0 (0.7–1.6) | 0.862 | 0.9 (0.6–1.4) | 0.662 |

*<sup>1</sup>Covariates with P-values <0.25 were included in the multivariable model. <sup>2</sup>P-value <0.05 was considered statistically significant. <sup>3</sup>Gender ‘Other’ was omitted from this analysis due to small sample size (n=45; of which eight were seropositive for Bm14 and four for Wb123).*

At the endemic foci level, results from the bivariate and multivariate analyses for Bm14 and Wb123 are presented in the **Supplementary Tables 11 and 12**, respectively. For the Southwest and La Cienaga foci combined, the multivariable model did not identify any covariate significantly associated with Bm14 or Wb123 Ab seropositivity. For the East focus, Bm14 Ab seropositivity was significantly associated with urban household settings (OR 2.5; 95%CI 1.2-5.0), in comparison to rural settings. No other covariate was significantly associated with Bm14 Ab seropositivity. The association between urban household settings and anti-LF Abs was also observed for Wb123 (OR 2.7; 95%CI 1.1–6.8).

Additionally, higher odds of Wb123 seropositivity were observed among mestizo (OR 4.5, 95%CI 1.3– 15.9) in comparison with mullato ethnicity. In comparison with households with 1-2 members, Wb123 Ab seropositivity showed a trend to be lower in larger households, with an OR of 0.4 (95%CI 0.2–1.1) for 3-4 members and 0.3 (95%CI 0.1–0.9) for five or more.

## 4. Discussion

Our findings suggest that Bm14 and Wb123 Ab seroprevalence showed distinct age-specific patterns and heterogeneous geographic distribution across the country. At the province level, there was little correlation in seroprevalence between the two Abs, and provinces with high seroprevalence for either Ab showed limited correspondence with historical LF-endemic areas. These findings highlight the need for context-specific interpretation of antifilarial Ab patterns before they are incorporated into PVS strategies in the DR.

Bm14 and Wb123 Ab seroprevalence displayed contrasting trends across age groups. Although non-significant, these age-specific seroprevalence patterns could reflect differences in antibody kinetics and marker specificity (20–22). Bm14 seropositivity can persist for years after the infection has been cleared, while Wb123 tend to wane more rapidly (19). In addition, Bm14 has a broader filarial cross-reactivity (21), which might partially explain the observed higher seroprevalence across age groups due to greater cumulative exposure to LF or other filarial infections (30). In the context of the DR, cross-reactivity with *Mansonella sp.* and potentially with non-filarial infections (e.g., *Strongyloides*) could partially explain our findings; however, there are limited data on the prevalence of these diseases in the DR. Wb123, in contrast, is expressed by L3 larvae, which take approximately 6–12 months following infection to develop into adult worms. This temporal relationship is particularly relevant when interpreting Wb123 seropositivity among children and young individuals, for whom the shorter lifetime window for infection could suggest that Ab detection is more likely to reflect recent transmission. Importantly, participants aged 5–14 years in the Southwest and La Ciénaga foci showing a high Wb123 seroprevalence represent an important signal of potential ongoing transmission that should be further investigated through PVS.

The geographical distribution of Bm14 and Wb123 Ab showed limited spatial overlap with historical LF-endemic municipalities. High seroprevalence of both Abs were identified in provinces across non-endemic areas of the country, with the provinces in the northwest consistently ranked as having the highest seroprevalence. In addition, surveys conducted between 2016 and 2024 identified Ag-positive people outside the historical LF-endemic areas. Agreement between high Abs seroprevalence municipalities and the location of Ag-positive people varied across survey-year; however, this might have been impacted by variation in survey design, such as targeted area or age group. Nevertheless, it is important to highlight that findings from both our analysis and previous surveys suggest potential LF transmission outside historically recognised LF endemic areas. In the past, population mobility between endemic and non-endemic areas, as well as cross-border mobility with Haiti, have been proposed as a potential explanation for ‘LF-cases’ identified in non-endemic areas (23). Given that there are still LF-endemic areas in Haiti that require MDA [ref] and the potential cross-border introduction of LF infections, there are additional considerations for PVS in the Dominican context. In our study, however, country of birth was not significantly associated with Abs seropositivity at the national and at the foci level.

The multivariable mixed-effects logistic regression models identified limited potential drivers of seropositivity both at the national and endemic foci levels. For both Abs, we identified a small number of seropositive participants and high heterogeneity among them, which limits the potential identification of factors associated with antifilarial Abs seropositivity. In the context of a predominantly night-biting mosquito (2). transmission is more likely to occur in and around households, during evening and sleeping hours, which might potentially limit individual behavioural characteristics to differentiate transmission risk. We found no consistent association between Ab seropositivity and measured indicators of social vulnerability, including socio-economic score, educational level, and number of household members. Socioeconomic and structural vulnerabilities have nevertheless been important considerations for LF elimination in the DR. Previous work in an urban poor area within La Ciénaga described challenges related to population density and mobility, weak infrastructure, insecurity and household organisation, although high MDA coverage was achieved through strategies tailored to the local context (31). Our findings therefore do not necessarily indicate that social vulnerability is unimportant for LF transmission or elimination, but rather that the individual and household-level factors investigated in this study did not clearly characterise seropositive participants in the near-PVS context in the DR.

This study has several limitations. First, to better understand the role of Abs in providing insights to guide PVS actions, comparison with Ag and microfilaremia (mf) results collected in the same individuals could help clarify whether Ab seropositivity reflects past or current infection, or cross-reactivity (17, 19); however, we did not have access to Ag results from this sampled population.

Instead, we compared our findings to Ag results from multiple PTS surveys conducted in the country. Our findings suggesting signals of ongoing transmission in the north of the country are not a novelty, as Ag-positive cases in the north have been reported in a 2016 nationwide *batey* survey (32); along with a nationwide re-mapping survey conducted between 2022 and 2024 (24). Bm14 seroprevalence might be overestimated due to cross-reactivity with another filarial disease. In contrast to the African context, where loiasis and onchocerciasis are known to co-exist with LF (21), there is little evidence in the DR about the presence of other filarial pathogens. Mansonellosis has been documented in Haiti, yet the presence of the pathogen in the DR is uncertain. Although there were reports of possible human infections with *Mansonella ozzardi* in Santo Domingo in the early 1980s, more recent reports do not confirm the ongoing transmission of the parasite (30, 33). Besides the challenges due to Abs interpretation, our sampling design limited our estimates to the province-level, which differs from the municipality-level used by the Dominican Ministry to guide LF elimination programmatic activities.

Although we included findings at the municipality-level in the Supplementary Material, particularly for municipalities where all data were obtained from a single community, our findings should not be generalised and require further investigation. Finally, only one household member was surveyed in over half of the households included in the analysis, limiting the detection of clustering and other potential spatial analyses.

By investigating Bm14 and Wb123 Ab distribution across demographic groups and geographic areas in the DR, this study contributed to understanding the potential benefits and limitations of the use of Abs in PVS activities in the Dominican context and more broadly. Even though the use of antifilarial Abs has been proven to contribute to LF surveillance worldwide, our results suggest that epidemiological gains might not be directly applicable to the DR context. Without clarification regarding other potential filarial pathogens in the country, the use of Bm14 is limited and might be overestimating seroprevalence. Despite these limitations, Wb123 distribution identified areas and age groups warranting targeted investigation for possible recent or residual transmission. As the country prepares to enter the next stage of its LF elimination programme, it is important to consider these findings to ensure that any future resurgence is detected and responded to in a timely manner during LF PVS.

## Financial support

This research was funded by the US CDC U01, grant number U01GH002238. CLL was supported by an NHMRC Investigator Grant (1193826). BS was supported by an NHMRC Investigator Grant (2034827). The funders had no role in study design, data collection and analysis, decision to publish, or preparation of the manuscript. This work was supported by the Operational Research and Decision Support for Infectious Diseases (ODeSI) program, which is funded by The University of Queensland’s Health Research Accelerator (HERA) initiative (2021–2028), and by the Collaborative Partnership Research Grant funding provided by the Halle Institute for Global Research at Emory University and The University of Queensland.

## Acknowledgments

We would like to thank the anonymised participants whose data are described here and the teams who collected the field data. The authors acknowledge the Dominican Republic Ministry of Public Health and Social Assistance and the Pedro Henriquez Ureña National University for their interest and commitment to the surveillance activity, and Dr Diana Martin and her team at the U.S. Centers for Disease Control and Prevention (CDC) for processing the serology samples. CDC played no role in the design or interpretation of these results. The conclusions in this paper are those of the authors and do not necessarily represent the views of the Centers for Disease Control and Prevention.

## Conflicts of interest

None to declare.

## Data Availability Statement

The data described can be found aggregated at the household level to preserve participants’ identities in https://github.com/BeatrisMartin/Lymphatic_filariasis_Dominican_Republic.git.

## Notes

### Competing Interest Statement

The authors have declared no competing interest.

### Author Declarations

Ethical approval was obtained from the National Council of Bioethics in Health (CONABIOS), Santo Domingo, DR (013-2019), the Institutional Review Board of Pedro Henriquez Urena National University, Santo Domingo, DR; the Mass General Brigham Human Research Committee, Boston, USA (2019P000094); and the Human Research Ethics Committee of The University of Queensland, Brisbane, Australia (2022/HE001475).

